# Khat use, sleep disturbances and khat-induced psychotic experiences: Evidence from a large-scale longitudinal Ethiopian cohort

**DOI:** 10.64898/2026.12.09.26370034

**Authors:** Laura Oetzel, Michael Odenwald, Matiwos Soboka, Zeleke Mekonnen, Sultan Suleman, Fasil Tessema, Markos Tesfaye, Marina Widmann, Hugh FGA Atkinson, Leila Tarokh, Kristina Adorjan

**Author notes:** Corresponding author: Laura Oetzel Department of Psychiatry and Psychotherapy University Hospital of Psychiatry University of Bern Bolligenstrasse 111 3000 Bern-60, Switzerland. This author is deceased (Fasil Tessema).

## Abstract

Khat is a psychoactive plant widely used around the Horn of Africa. Sleep disturbances may constitute one mechanism through which khat use contributes to adverse mental outcomes. This longitudinal study examined whether sleep may help identify problematic khat use patterns, whether khat consumption predicts sleep disturbances and whether sleep partially mediates the relationship between khat use and khat-induced psychotic experiences. The study was conducted at Gilgel Gibe Field Research Center in Ethiopia and included 685 men aged 18–40 years assessed during the dry and rainy seasons. Self-reported khat use, sleep patterns and khat-induced psychotic experiences were assessed. Higher khat consumption predicted shorter sleep duration at the between- and within-person level (β = −0.02, p < .001) in linear mixed-effects models. A zero-inflated negative binomial mixed model showed that higher between-person khat consumption predicted more sleepless days (β = 0.02, p < .001). The indirect effect was significant (ACME = 4.17 × 10^−4^, p = .01), indicating mediation of the association between khat use and psychotic experiences by sleep. These findings suggest that sleep may represent an important mechanism linking khat use to psychotic experiences and highlight sleep as a potential target for prevention and intervention strategies in resource-limited settings.

## Introduction

Mental health conditions represent a major and growing global public health challenge, affecting approximately one in seven people worldwide and accounting for an estimated 5.2% of global Disability-Adjusted Life Years (DALYs) [1]. Beyond their impact on individual well-being and quality of life, mental disorders have substantial economic consequences, with depression and anxiety alone estimated to cause annual global productivity losses of nearly US$1 trillion [1]. Despite this burden, mental health systems remain underfunded, particularly in low- and middle-income countries (LMICs), where treatment gaps are compounded by limited funding, shortages of mental health professionals, inadequate infrastructure, and insufficient integration into primary care [1,2]. As a result, many individuals remain untreated or lack access to evidence-based interventions. Identifying preventive targets and developing efficient approaches to allocate limited resources are therefore key public health priorities.

Increasing evidence suggests that addressing potentially modifiable behavioural and environmental risk factors may substantially reduce the population-level burden of mental disorders [3,4]. Factors such as childhood adversities and substance use have consistently been associated with increased risk for a broad range of psychiatric conditions [3]. However, while numerous risk factors for mental disorders have been identified, substantially less is known about the mechanisms and pathways through which these factors exert their influence on mental health outcomes [5]. A better understanding of such mechanisms is essential for the development of targeted prevention and intervention efforts, particularly in resource-limited settings.

A relatively unique and potentially modifiable substance-related risk factor in countries of the Horn of Africa, particularly Ethiopia, is the consumption of khat (*Catha edulis*), a plant containing psychoactive alkaloids with stimulant properties [6,7]. Although khat use is particularly prevalent in these settings, its pharmacological similarities to amphetamine-type stimulants make it relevant to the broader study of stimulant-related harms, including those associated with amphetamine use in Western countries. Khat leaves contain several amphetamine-like compounds, including cathinone, cathine and norephedrine, which exert stimulating and euphorigenic effects on the central nervous system [8]. Among these, cathinone (S(-)-α-aminopropiophenone) is considered the primary psychoactive component [8–10]. Similar to amphetamine, cathinone acts on the mesolimbic dopaminergic system by increasing dopamine release in regions such as the nucleus accumbens and caudate nucleus [8]. Khat consumption is widespread in several East African countries and the Arabian Peninsula, particularly Ethiopia, where its use is deeply embedded in social, cultural and occupational contexts [11,12]. At the same time, a growing body of research has linked khat consumption to a range of adverse mental health outcomes, including dependence, psychological distress and psychotic symptoms [6,12,13]. Notably, previous findings suggest that the duration of daily khat chewing may represent an important indicator of problematic use and dependence severity, with longer chewing times being associated with increased experienced burden and addiction-related symptoms [14,15].

The current literature suggests that sleep disturbances may be a potential mechanism through which khat consumption contributes to adverse mental health outcomes [16,17]: Several studies have reported associations between increased khat use and impaired sleep, including reduced sleep quality, insomnia and nightmares [17–21]. Such disturbances have been observed both during periods of active khat consumption [18] and following withdrawal [19]. Moreover, khat is commonly used to promote wakefulness and alertness, which may further contribute to sleep disruption [11,22].

Sleep quality and duration have been identified as risk factors for a broad range of mental disorders across diverse study designs, including cross-sectional and longitudinal cohort studies, with evidence further supported by meta-analytic findings [16,23]. In particular, sleep disturbances have consistently been observed in individuals at ultra-high risk for psychosis, both in subjective self-reports and objective sleep assessments [24]. In people living with schizophrenia spectrum disorders, sleep disturbances have also been identified as important predictors of relapse and subsequent symptom worsening [25]. Moreover, sleep abnormalities appear to persist across different stages of psychotic disorders, with evidence indicating alterations in sleep quality and sleep architecture throughout the course of illness [26].

Given the growing recognition of sleep as a transdiagnostic mechanism underlying psychopathology, these findings suggest that sleep disruption may constitute an important pathway linking khat use to mental health symptoms. However, existing evidence is largely limited to cross-sectional studies, with comparatively little research examining longitudinal or within-person associations over time. This limitation restricts conclusions regarding temporal dynamics and potential causal mechanisms underlying the relationship between khat use, sleep and mental health outcomes.

In line with these findings, the current study employed both an exploratory and hypothesis-driven approach to further clarify the role of sleep in the relationship between khat consumption and psychotic experiences. Specifically, the study aimed (1) to undertake exploratory analysis of khat consumption and sleep patterns to identify and describe extreme user groups, (2) to test whether khat use affects sleep duration and (3) to validate whether sleep duration mediates the association between khat use and khat-induced psychotic experiences.

## Methods

### Study Design

A detailed description of the study procedures has been published previously [12]. Therefore, only the aspects relevant to the present analyses are summarized here.

The parent study employed a prospective longitudinal cohort design with two assessment waves: T1 (February–March 2015, dry season, limited khat availability) and T2 (November–December 2015, post-rainy season, abundant khat availability). Interviews assessing khat use, sleep-related variables and psychotic experiences were conducted by trained local interviewers.

### Study population and recruitment

The study was conducted at the Gilgel Gibe Field Research Center (GGFRC) in southwestern Ethiopia, a health and demographic surveillance area operated by Jimma University. Participants were recruited from existing census data using a two-stage cluster sampling procedure, resulting in 1,100 randomly selected men aged 18–40 years from two urban and three rural administrative areas. Eligibility criteria included male sex, fluency in Amharic or Afaan Oromo, and at least six months of residence in the study area. Exclusion criteria were severe alcohol or other substance use disorders and severe developmental or neurological disorders.

The final analytical sample, including only participants retained at T2, consisted of 685 individuals. Of the randomly selected sample, 853 individuals agreed to participate. At T1, 12 participants were excluded due to neurological findings (n = 1), missing T1 data (n = 2) or withdrawal of consent during the interview (n = 9). A further 156 participants were lost to follow-up at T2. The final analytical sample had a mean age of 28.64 years (SD = 6.62) and a median age of 29 years.

Ethical approval was obtained from Jimma University and Ludwig Maximilian University of Munich. All participants provided written informed consent prior to participation. All interviews were conducted by local enumerators located in the GGFRC. Interviewers received an initial five-day training conducted by local and international mental health experts, followed by a three-day refresher training prior to T2. The training included instruction on the assessment instruments, role-play exercises and supervised field practice.

## Materials

### Self-report of khat use

Khat consumption was assessed using an adapted Timeline Follow-Back Method (TLFB) procedure [27]. Participants were asked to retrospectively report the number of hours spent chewing khat on each day during the previous week. Daily chewing durations were summed to generate a continuous measure of total weekly khat consumption. In addition, the total number of khat bundles consumed during the previous week was computed as a further continuous indicator of khat use. Coping-related khat use was additionally assessed using the item: “Does khat help you cope with your problems?”.

### Sleep-related variables

Sleep was assessed using two continuous variables: Average sleep duration was measured by asking participants: “On average, how many hours did you sleep per 24 hours during the last week?” Khat-related sleep loss was assessed by the question: “How many nights did you not sleep at all during the last week because of chewing khat?”.

### Psychotic experiences

Khat-induced psychotic experiences during the last 6 months were assessed using four items from the Composite International Diagnostic Interview (CIDI Core Version 2.1, 12-month version) [28]: G2 (feeling followed), G2b (beliefs of being talked about or laughed at), G18 (auditory hallucinations) and G21 (unusual bodily sensations). Psychotic experiences were considered khat-induced when they occurred within six hours after khat consumption. Symptoms were coded as present irrespective of participants’ insight into the nature of the experiences or fulfilment of clinical diagnostic criteria. A dichotomous variable was computed and coded as positive when participants affirm at least one item.

### Statistical analyses

All analyses were conducted in R Studio (version 4.3.3). To explore the feasibility of defining extreme khat users based on sleep duration, stacked bar charts were created separately for both assessment waves. This approach was based on previous findings indicating seasonal differences in khat consumption patterns between the dry and rainy seasons [12]. The charts illustrated participants’ average daily sleep duration during the previous week, average time spent chewing khat and the remaining time after subtracting these activities. The latter variable was termed “functional time” in accordance with previous terminology [14]. Participants with missing data were excluded from the graphical representations.

As the average working day in Ethiopia consists of approximately eight hours [29], khat-chewing individuals with eight or fewer remaining hours of functional time were categorized as an exploratory subgroup of extreme khat users. This classification was based on the assumption that maintaining regular occupational functioning becomes increasingly difficult when only eight or fewer hours remain for all activities other than sleep and khat use. Even occupations with fewer working hours are likely to be substantially affected, as essential daily activities such as eating, commuting and social interactions also require time. This focus on time consumed by khat use is also broadly consistent with the DSM-5 criterion for stimulant use disorder, which considers the amount of time spent obtaining, using or recovering from stimulant use [30]. However, the eight-hour threshold is not an empirically established cut-off and should therefore be considered a pragmatic, exploratory classification. Because a larger number of individuals with severely reduced functional time were observed at T2, this assessment wave was selected for further exploratory analyses. Specifically, differences in the number of khat bundles consumed during the previous week and coping-related khat use were examined. As the normality assumption was violated in both subgroups for khat bundle consumption, a Wilcoxon rank-sum test was conducted. Associations with coping-related khat use were examined using a chi-square test.

Associations between the independent variable khat consumption and both sleep variables as outcomes were examined using multilevel models with random intercepts to account for repeated observations within individuals. The time-varying variable representing hours spent chewing khat was decomposed into within-person (Level 1) and between-person (Level 2) components. For average sleep duration, a linear mixed-effects model was fitted and diagnostic testing supported model assumptions (R package *lme4*).

Khat-related sleep loss was analysed using generalized linear mixed models because the variable represented count data with substantial percentages of reported zeros (T1: 70.0%; T2: 75.3% of all available observations). Poisson, zero-inflated Poisson and zero-inflated negative binomial models were compared using Akaike Information Criterion (AIC) values (Poisson: AIC = 2279.12; zero-inflated Poisson: AIC = 2194.58; zero-inflated negative binomial: AIC = 2137.54), together with dispersion and zero-inflation diagnostics. Based on these comparisons, a zero-inflated negative binomial model was selected as the best-fitting model, with no relevant assumption violations detected (R package *glmmTMB*).

Multilevel models are relatively robust to missing data under missing-at-random assumptions. All participants were included in the analysis of average sleep duration. For the khat-related sleep loss model, missingness was below 5%, with exclusions primarily due to missing outcome data [31]. Consequently, no explicit imputation procedures were applied.

To examine the potential mediating role of sleep, a mediation analysis was conducted with khat consumption as the predictor, average sleep duration as the mediator, and khat-induced psychotic experiences as the outcome using the mediation package in R. Indirect effects were estimated using nonparametric bootstrapping with 1,000 simulations while controlling for age of the participants. Only T2 variables were included in this analysis because khat availability and khat-induced psychotic experiences were strongly influenced by seasonal variation. Participants with missing data on variables included in the mediation model were excluded using complete-case analysis (n = 77). Given the moderate proportion of missingness, the absence of clear indications of systematic missingness (Little’s MCAR test: χ^2^(31) = 33.8, p = .33) and the methodological complexity of combining multiple imputation with the applied mediation framework, no explicit imputation procedure was implemented.

## Results

### Descriptives

Table 1 presents the descriptive statistics of the study variables across both assessment waves. While the sleep-related variables showed little variation between T1 and T2, both, time spent chewing khat and the prevalence of khat-induced psychotic experiences increased by approximately 50% at T2 relative to T1.

**Table 1.** Descriptives.

| Variables | T1 (n = 685) | T2 (n = 685) |
|---|---|---|
| Hours of khat chewing last week<br>Mean (SD) | 8.0 (11.7) | 16.3 (19.1)<sup>a</sup> |
| Average sleep<br>Mean (SD) | 7.5 (1.4)<sup>b</sup> | 7.5 (1.4)<sup>c</sup> |
| Sleep loss (nights completely without sleep due to khat use)<br>Mean (SD) | .58 (1.2)<sup>d</sup> | .5 (1.1)<sup>e</sup> |
| Khat-induced psychotic experiences<br>n (%) | 57 (8) | 83 (12)<sup>f</sup> |

*Note:* The number and percentages of affirmative answers are portrayed for the dry (T1) as well as the post rainy season (T2).
<sup>a</sup> 71 missing values were not utilized for the calculation of the percentage
<sup>b</sup> 4 missing values were not utilized for the calculation of the percentage
<sup>c</sup> 1 missing value was not utilized for the calculation of the percentage
<sup>d</sup> 85 missing values were not utilized for the calculation of the percentage
<sup>e</sup> 40 missing values were not utilized for the calculation of the percentage
<sup>f</sup> 1 missing value was not utilized for the calculation of the percentage

### Exploration: Extreme khat users

The stacked bar charts revealed differences in functional time between T1 and T2, with a greater proportion of participants showing reduced time remaining for activities other than sleep and khat use at T2. Figure 1 presents the distributions for both assessment waves. Compared to T1, participants at T2 generally spent more time chewing khat and a small subgroup, particularly evident at T2, had only few remaining hours for activities not related to sleep or khat consumption.

**Figure 1.**
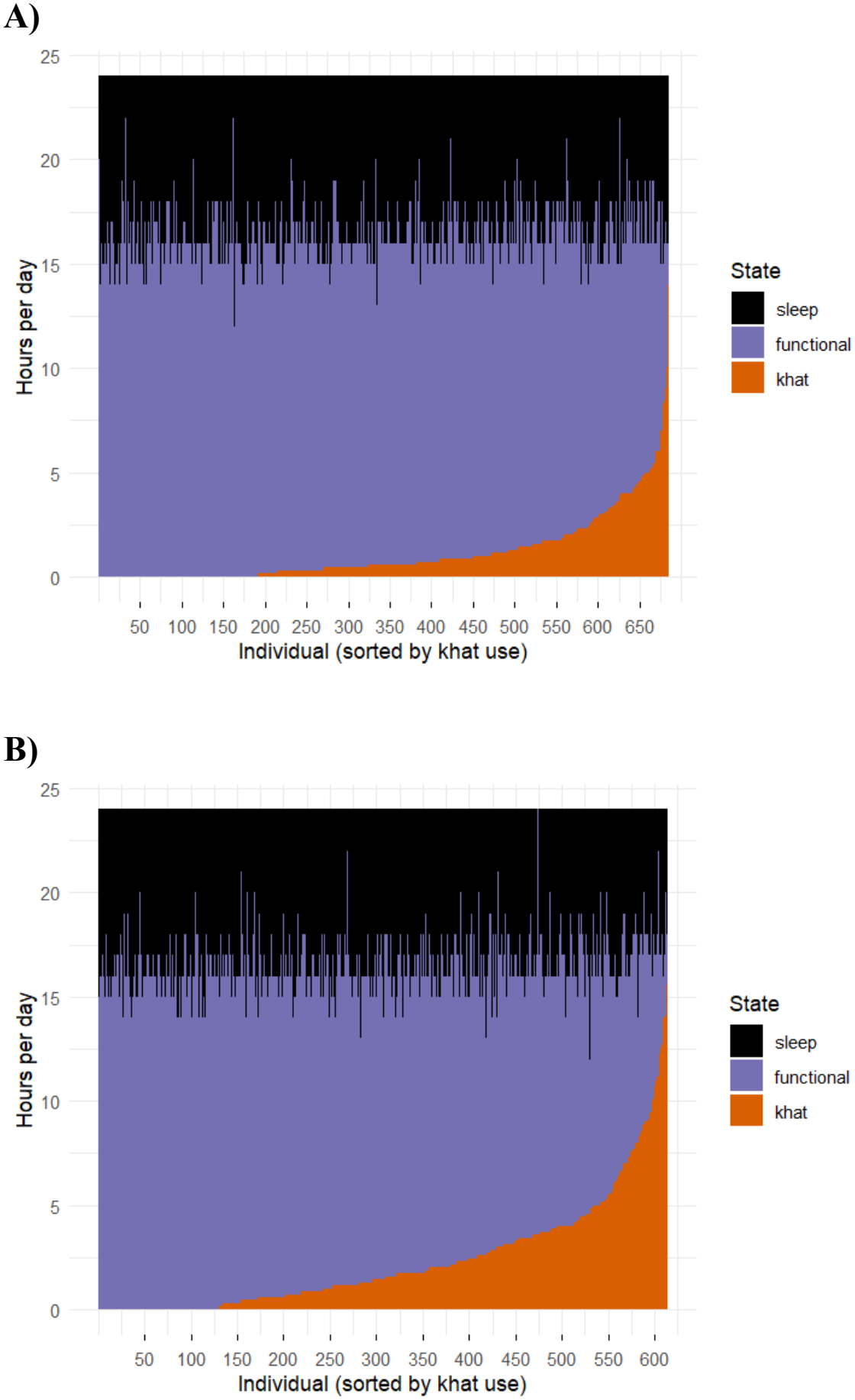
Stacked bar charts illustrating average sleep duration, time spent chewing khat and functional time at A) T1 and B) T2. *Note*. N = 681 (for T1); N = 613 (for T2). Only participants with complete data for all variables included in the graphical analyses were retained.

The subgroup of extreme users comprised seven participants at T1 and 20 participants at T2. At T1, participants reported between 7 and 14 hours of khat chewing (M = 9.82, SD = 2.42, IQR = 2.64), with 2-8 hours of functional time (M = 6.47, SD = 2.10). At T2, khat chewing ranged from 4.57 to 15.57 hours (M = 11.39, SD = 2.66, IQR = 3.61). Consistent with the visual results presented in Figure 1, these findings indicate greater khat use for the group of extreme users at T2 than at T1. Functional time ranged from 2 to 8 hours at T2 (M = 5.71, SD = 1.85), like the range observed at T1.

Exploratory subgroup analyses indicated that participants with severely reduced functional time reported significantly greater khat bundle consumption compared to the remaining sample (see Table 2). In addition, participants with severely reduced functional time were significantly more likely to report coping-related khat use.

**Table 2.** Participant characteristics for extreme khat users versus all other participants at T2.

| Variables | Extreme users | All other participants | Difference tests |
|---|---|---|---|
| Age<br>M (SD) | 30.3 (6.9) | 28.6 (6.59) | *t*(611) = -1.094, *p* = 0.27, *d* = -0.25 |
| Khat bundles<br>M (SD) | 5.75 (2.16) | 2.77 (1.95) | *W* = 1346, *p* < .001\*\*\*, *r* = 0.246 |
| Coping-related khat use<br>N (%) | 12 (60) | 176(29.7) | χ<sup>2</sup>(1) = 6.20, *p* = .013\*, *φ* = 0.10 |

Note. N = 613 (n = 20 for extreme users; n = 593 for all other participants). Khat bundles = Amount of khat bundles chewed during the last week. The proportion of affirmative responses regarding coping-related khat use is shown. Age differences were assessed using a two-sided independent-samples t-test. Khat bundle consumption was compared using the Wilcoxon rank-sum test, while coping behaviour was assessed using a χ<sup>2</sup> test. Effect sizes were calculated as Cohen’s *d* for age, the Wilcoxon effect size *r* for khat bundle consumption and phi (φ) for coping-related khat use.
\* p < .05. \*\* p < .01. \*\*\* p < .001.

### Mixed models predicting sleep

For the linear mixed model predicting average sleep duration (n = 685), higher between-person khat consumption was associated with reduced sleep duration (β = −0.02, SE = 0.003, *t*(661.2) = −6.99, p < .001). Similarly, higher within-person khat consumption predicted shorter sleep duration (β = −0.02, SE = 0.005, *t*(637.1) = −3.54, p < .001). The model explained 5.1% of the variance through fixed effects alone (marginal R^2^) and 25.3% when including both fixed and random effects (conditional R^2^). Figure 2 illustrates the between-person and within-person associations between khat consumption and sleep duration.

**Figure 2.**
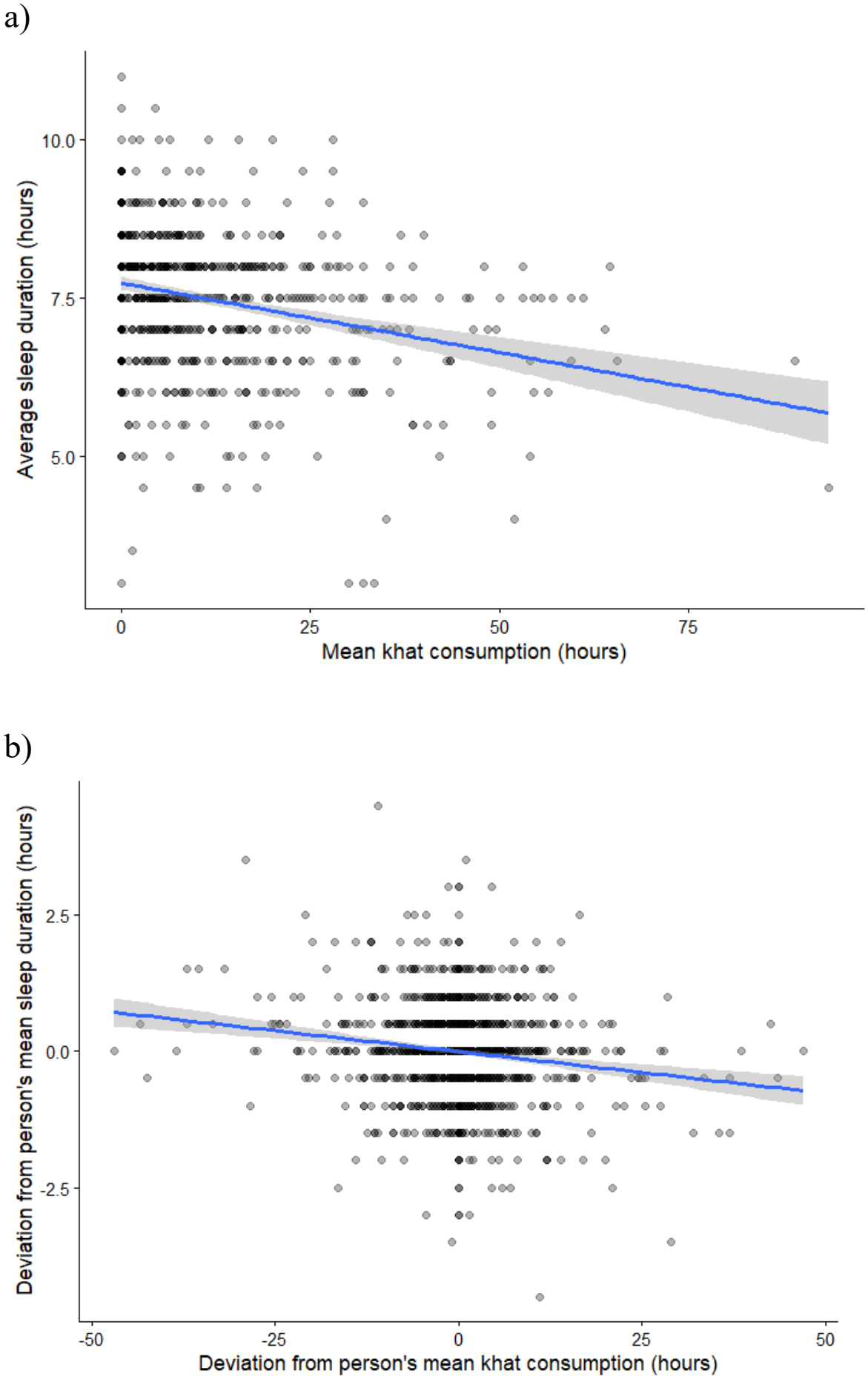
Association between khat consumption and sleep duration: between-person effects (a) and within-person effects (b) *Note*. Panel A shows the between-person association between mean khat consumption and mean sleep duration, calculated across T1 and T2. Panel B shows the within-person association between deviations from each person’s mean khat consumption and corresponding deviations from their mean sleep duration. The lines represent ordinary least-squares linear regression fits with 95% confidence intervals based on the data presented.

For the prediction of khat-related sleep loss (n = 654), the zero-inflated negative binomial model indicated that higher between-person khat consumption was associated with increased sleep loss (β = 0.02, SE = 0.005, *z* = 4.09, p < .001). In contrast, within-person khat consumption was not significantly associated with sleep loss (β = 0.01, SE = 0.007, *z* = 1.78, p = .07). The detailed model outputs with model specifications can be found in Table S1 and S2 online.

### Mediation model predicting khat-induced psychotic experiences

Higher khat consumption was associated with reduced sleep duration, which in turn was related to an increased likelihood of psychotic experiences (see Figure 3). The indirect effect was significant (ACME = 4.17 × 10^−4^, 95% CI [9.88 × 10^−5^, 8.43 × 10^−4^], p = .01), indicating a significant mediation effect. The direct effect of khat consumption on psychotic experiences remained significant after inclusion of the mediator (ADE = 1.08 × 10^−3^, 95% CI [1.33 × 10^−4^, 1.74 × 10^−3^], p = .028), suggesting partial mediation. Approximately 27.8% of the total effect was mediated through average sleep duration.

**Figure 3.**
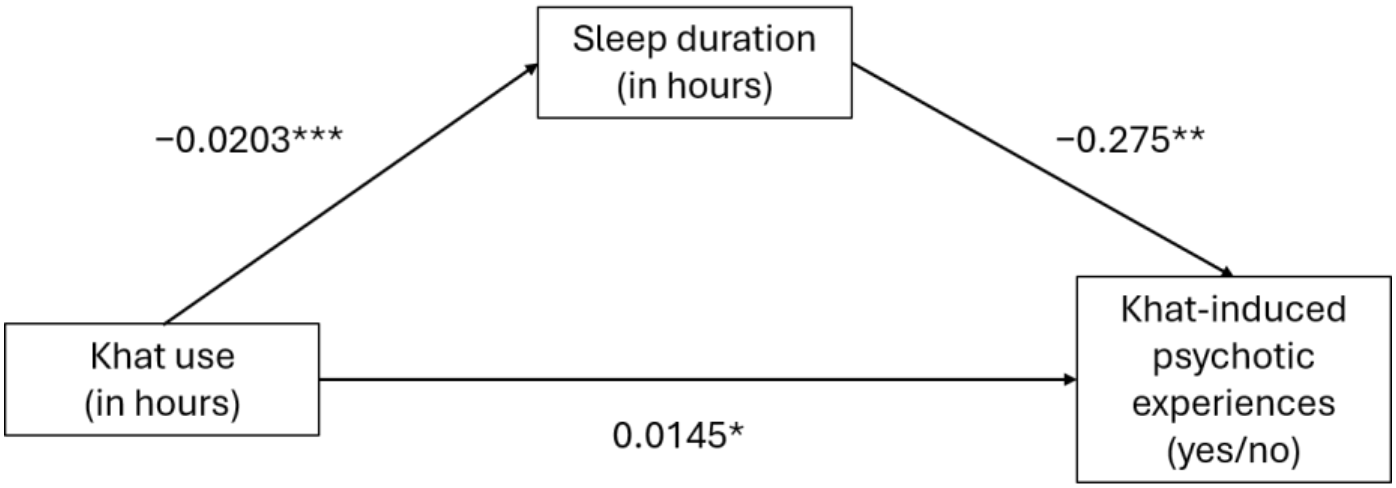
Mediation graph of khat use on khat-induced psychotic symptoms with sleep duration as mediator. *Note*. N = 608. Path coefficients represent unstandardized regression coefficients. The *a* path was estimated using linear regression, while the *b* and *c′* paths were estimated using logistic regression. * p < .05. ** p < .01. *** p < .001.

## Conclusions

Graphical analyses indicated that, particularly following the rainy season, a small subgroup of individuals had only a limited amount of time remaining in the day for activities other than sleep and khat consumption. Average sleep duration was predicted by khat use at both the within- and between-person level, with higher levels of consumption associated with reduced sleep. In contrast, khat-related sleep loss was significantly predicted only by between-person differences in khat use. Furthermore, khat consumption appeared to predict khat-induced psychotic experiences both directly and indirectly through reduced average sleep duration.

The average duration of khat use and sleep during the dry season was comparable to baseline findings reported in previous studies [14]. Graphical exploration of the two assessment waves suggested a potential new approach for identifying extreme or potentially problematic khat users. In a small subgroup of khat-chewing participants, remaining functional time was markedly reduced, in some cases leaving only a few hours per day for activities unrelated to sleep or khat consumption. The current cutoff used to define this exploratory subgroup was based on the average working hours in Ethiopia [29] together with consideration of the time required for basic daily functioning. However, this threshold should be regarded as preliminary and requires further validation and refinement in future studies.

Additionally, although no specific hourly threshold for khat consumption was used as an inclusion criterion, participants classified as extreme users at both T1 and T2 generally demonstrated high levels of khat chewing. Except for one participant at T2, all participants reported an average of more than 6 hours of khat chewing per day. This threshold has some empirical support, as consuming khat for 6 or more hours per session has been associated with greater liability for dependence and cardiovascular problems [32,33]. The participant who reported approximately 4.5 hours of khat chewing per day at T2 was nevertheless retained in the extreme-user group. Although their average chewing duration was lower than that of the other participants, it still accounted for more than one-third of their remaining waking day when average sleep requirements were considered. Given the substantial time allocated to khat use and the limited functional time remaining (less than 8 hours), this was considered consistent with the extreme-use profile.

Exploratory subgroup analyses indicated that individuals with severely reduced functional time consumed significantly more khat bundles and were more likely to report coping-related khat use. Both findings may reflect increased consumption severity and potentially more functionally impairing patterns of use, particularly regarding the increasing allocation of time to substance use at the expense of occupational, social and daily functioning, which represents a core component of substance use disorder diagnoses [30]. Nevertheless, associations with psychopathology, dependence severity and broader functional impairment require further investigation in future research.

In line with previous predominantly cross-sectional studies [16,17,34], higher khat consumption was negatively associated with sleep duration. The present findings extend both the theoretical and empirical understanding of this relationship. From a biological and toxicological perspective, these findings are plausible given the amphetamine-like psychoactive properties of khat and its active compounds [35– 37], as psychostimulants acting on dopaminergic pathways have repeatedly been associated with disrupted sleep regulation and reduced sleep duration.

Importantly, the current study further strengthens existing evidence by demonstrating not only between-person but also within-person associations between khat use and sleep. Thus, the observed relationship does not merely reflect stable differences between individuals that may be attributable to third variables but also appears sensitive to fluctuations in khat consumption within the same person over time. A similar pattern emerged for khat-related sleep loss. Although the within-person effect did not reach statistical significance, a tendency toward an association was observed, providing an important basis for future research. Khat-related sleep loss should be further investigated at the within-person level in order to better understand short-term temporal dynamics.

Additionally, the mediation analysis suggested a potential mechanistic pathway linking khat consumption to khat-induced psychotic experiences through reduced sleep duration. These findings provide preliminary groundwork for future studies that examine these pathways jointly rather than in isolation. In this regard, the present study integrates two previously separate lines of research: one focusing on the effects of khat use on sleep disturbances [21] and another examining sleep as a predictor and transdiagnostic pathway contributing to the emergence and worsening of psychopathology [23]. Our findings suggest that sleep disruption may represent more than a secondary consequence of khat consumption and could plausibly contribute to the emergence of psychotic experiences. Experimental sleep-restriction studies in otherwise healthy individuals have shown that reducing sleep can increase paranoia, hallucinatory experiences and cognitive disorganization [38,39]. Furthermore, in individuals with psychosis, sleep dysfunction likely exacerbates psychotic symptoms, which in turn further disrupt sleep, suggesting a bi-directional relationship between sleep and psychosis. For example, when individuals with psychosis are treated with anti-psychotics improvements in sleep are seen[40,41]. Nevertheless, the mediation findings should be interpreted cautiously considering the methodological limitations outlined below.

The strengths of the present manuscript lie in its novel perspective on the emerging field examining the adverse mental health effects of khat consumption. To our knowledge, this study is among the first to investigate the relationship between khat use and sleep duration using a longitudinal design while additionally examining within-person associations over time. By demonstrating temporal associations between changes in khat consumption and sleep duration, the findings represent an important step toward clarifying potential causal relationships. Furthermore, the preliminary evidence supporting a mediating role of sleep provides an initial basis for future research investigating sleep as a potential mechanism linking khat use to adverse mental health outcomes, including khat-induced psychotic experiences and psychotic symptoms more broadly. Finally, given that khat contains amphetamine-like alkaloids, these findings may also provide insights relevant to the study of amphetamine-type stimulant use, particularly regarding the potential role of sleep in the relationship between stimulant exposure and adverse mental health outcomes.

Nevertheless, several limitations of the current study should be considered. First, the analyses were based on only two assessment timepoints, each referring to the preceding week. While this design allowed the examination of seasonal differences, including increased khat chewing duration and a larger subgroup of individuals with eight or fewer remaining hours available for functional time during the rainy season, it limits conclusions regarding more fine-grained temporal dynamics. More frequent and detailed assessments over extended periods would strengthen the robustness of the findings. One promising methodological approach may be ecological momentary assessment (EMA), which involves repeated real-time assessments in participants’ natural environments [42]. Using EMA, khat consumption patterns and sleep duration could be assessed for longer assessment periods with greater temporal precision and potentially reduced measurement error associated with recall bias. Such fine-grained longitudinal assessments would allow future studies to replicate and further strengthen the present findings while providing deeper insight into the temporal interplay between khat use, sleep disturbances and adverse mental health outcomes.

The mediation findings reported in the present study should be considered preliminary and interpreted as an initial attempt to examine a potential sleep-related mechanistic pathway linking khat use to psychotic experiences. Importantly, the temporal frameworks of the assessed variables differed substantially, with khat use and sleep referring to the previous week, whereas psychotic experiences were assessed over a six-month recall period. Consequently, temporal ordering, causal interpretation and theoretical clarity remain limited. The observed mediation effect therefore represents a statistical association that requires replication in studies employing clearly defined temporal sequences and prospective assessment designs. Further research should also establish the clinical relevance of this potential pathway and examine its relationship with a broader range of mental health outcomes.

Finally, the current findings are limited to a representative male sample aged 18 to 40 years. Whether these associations generalize to women or other age groups remains unclear and should be examined in future research.

This manuscript, together with future research focusing on the role of sleep within the previously outlined context, may contribute to the development of more sensitive diagnostic and prevention approaches. Sleep disturbances could potentially serve as an early indicator of problematic khat use. If sleep duration and/or sleep quality deteriorate substantially, targeted efforts could focus on stabilizing affected individuals in order to prevent the development or worsening of psychopathology and other adverse mental health outcomes. Furthermore, advances in this line of research may not only inform preventive strategies but also contribute to the development of targeted interventions. In this context, sleep may emerge as a central target for intervention planning and implementation.

## Data Availability Statement

De-identified individual participant data underlying the results reported in this article (including text, tables, figures and appendices), together with a partial data dictionary, will be made available under controlled access conditions. Participant consent for unrestricted public data sharing was not explicitly obtained at the time of data collection. Therefore, access to the data is subject to ethical and confidentiality restrictions.

In addition to the participant data, the statistical analysis plan and analytical code are available upon reasonable request.

Access to the data may be granted on a case-by-case basis to researchers who provide a methodologically sound research proposal, subject to review and approval by a designated review committee. Data sharing is intended primarily for purposes of replication and individual participant data meta-analyses.

Approved requests will require a signed data access agreement. Data will be shared through a secure private link for a limited access period.

Requests for access should be directed to.

## Ethics approval statement

This study was conducted in accordance with the ethical principles of the Declaration of Helsinki and received ethical approval from Jimma University Institutional Review Board (Ref: RPGC/546/2014 and Ref: IHRPGD/2069/2017), and the Ludwig-Maximilians-Universität Institutional Review Board. Written informed consent was obtained in participants’ preferred language (Afaan Oromo or Amharic).

## Acknowledgements

This study was conducted as a collaborative effort between Jimma University, Jimma, Ethiopia; the Institute of Psychiatric Phenomics and Genomics (IPPG), LMU University Hospital, Munich, Germany and the University of Konstanz, Konstanz, Germany. We extend our sincere thanks to all study participants and to the local research team for their important contributions to the study.

## Author contributions

LO: conceptualisation, data curation, methodology, formal analysis, visualisation, writing – original draft

MO: conceptualisation, investigation, data curation, methodology, formal analysis, visualisation, funding acquisition, project administration, resources, supervision, validation, writing – original draft MS: investigation, methodology, project administration, writing – review & editing

ZM: investigation, methodology, resources, writing – review & editing SS: investigation, methodology, resources, writing – review & editing FT: conceptualisation, investigation, data curation, methodology

MT: methodology, supervision, validation, writing – review & editing

MW: investigation, data curation, project administration, writing – review & editing HA: data curation, writing – review & editing

LT: methodology, visualisation, writing – review & editing

KA: conceptualisation, data curation, methodology, funding acquisition, project administration, resources, supervision, validation, writing – review & editing

All living authors approved the final version of the manuscript and agree to be personally accountable for their own contributions, ensuring that any questions related to the accuracy or integrity of any part of the work are appropriately investigated, resolved and documented in the scientific literature. Fasil Tessema, who passed away before he could review the final version, made a substantial contribution to the work.

