## Supplementary Table S1 for "Khat use, sleep disturbances and khat-induced psychotic experiences: Evidence from a large-scale longitudinal Ethiopian cohort"

Linear mixed-effects model predicting average sleep duration from weekly hours spent chewing khat

| Fixed Effects | | | | | |
|---|---|---|---|---|---|
| | Est | SE | df | t | p |
| (Intercept) | 7.7 | .07 | 1150 | 116.72 | < .001*** |
| season | .04 | .08 | 673.4 | 0.49 | .62 |
| hours_between | -.02 | .003 | 661.2 | -6.99 | < .001*** |
| hours_within | -.02 | .005 | 637.1 | -3.54 | < .001*** |
| Random Effects | | | | | |
| | Variance | SD | | | |
| individ (Intercept) | .41 | .64 | | | |
| residuals | 1.51 | 1.23 | | | |
| Model fit | | | | | |
| $R^2$ | Marginal | Conditional | | | |
| | .051 | .253 | | | |

Note. N = 685. season = season variable for T1 and T2; hours_between = hours spent chewing khat decomposed into between individuals variance; hours_within = hours spent chewing khat decomposed into within individuals variance; individ = individual ID. p-values for fixed effects calculated using Satterthwaites approximations. Model equation: sleep ~ time + hours_between + hours_within + (1 | individid). The intraclass correlation coefficient (ICC) was .24.

* $p < .05$. ** $p < .01$. *** $p < .001$.
