## Supplementary Table S2 for "Khat use, sleep disturbances and khat-induced psychotic experiences: Evidence from a large-scale longitudinal Ethiopian cohort"

Zero-inflated negative binomial mixed-effects model predicting khat-related sleep loss from weekly hours spent chewing khat

| Fixed Effects | | | | |
|---|---|---|---|---|
| | Est | SE | z | p |
| (Intercept) | -.73 | .14 | -5.09 | < .001*** |
| season | -.30 | .14 | -2.15 | .03* |
| hours_between | .02 | .005 | 4.09 | < .001*** |
| hours_within | .01 | .007 | 1.78 | .07 |
| Random Effects | | | | |
| | | Variance | SD | |
| individ (Intercept) | | .29 | .54 | |
| Model fit | | | | |
| $R^2$ | | Marginal | Conditional | |
| | | .057 | .243 | |

Note. N = 654. season = season variable for T1 and T2; hours_between = hours spent chewing khat decomposed into between individuals variance; hours_within = hours spent chewing khat decomposed into within individuals variance; individ = individual ID. Model equation: sleep_loss ~ time + hours_between + hours_within + (1 | individid). Dispersion diagnostics indicated no evidence of overdispersion (dispersion = 0.86, $p = .53$) and the zero-inflation test was non-significant (ratioObsSim = 1.01, $p = .73$).

* $p < .05$. ** $p < .01$. *** $p < .001$.
